# Development and Validation of WHO-Traceable Secondary Reference Reagents for NAAT-Based Diagnosis of Dengue Virus Serotypes 1–4

**DOI:** 10.64898/2026.12.02.26369349

**Authors:** Sanyukta Bholay, Kaviya Ganesan, Prapti Nanda, Jigme Wangchuk, Bhuvana Sharma, Lalith Kishore, Anuradha Tripathy, Naveen Kumar, Rajesh Pandey, Mansi Rajendra Malik, Taslimarif Saiyed, Colin Jamora, L. S. Shashidhara, Tanay Bhatt

## Abstract

Communicable disease diagnostics forms an indispensable part of global healthcare. To enable comparison and maintain reproducibility across diagnostic laboratories, the development of traceable reference material is essential. The World Health Organization (WHO) has produced and characterised primary reference standards for pathogens of global significance through extensive inter-laboratory comparisons, assigning each standard a defined unitage, which allows cross-platform analysis of test data. However, limited availability and lack of representation of local variants limit the widespread use of these primary standards, prompting the need for country-specific secondary reference reagents which are directly calibrated to the WHO primary standards, ensuring traceability. Here, we report the development and characterisation of Indigenous Secondary Reference Reagents, traceable to the primary WHO Reference Reagents for the four Dengue virus serotypes (DENV-1–4), undertaken by the Centre for Cellular and Molecular Platforms (C-CAMP) in collaboration with the National Centre for Biological Sciences (NCBS) under the Indigenisation of Diagnostics (InDx) Program. Each reagent was produced from an Indian clinical isolate, characterised by whole-genome sequencing, and assessed for fill homogeneity and thermal stability. In a collaborative study across six independent laboratories, the reagents were assigned Units/mL (U/mL) values of 154,657 (DENV-1), 136,339 (DENV-2), 29,992 (DENV-3) and 45,874 (DENV-4), with inter-laboratory geometric coefficients of variation of 43–75%. These standards address the lack of local variant representation and fulfil the demand for indigenously produced, calibrated, and well-characterised references that will help in accurate diagnosis and strengthen dengue surveillance nationally.

## Introduction

Dengue virus (DENV) is a pathogenic, mosquito-borne single-stranded RNA virus that causes dengue fever. Due to the often-fatal nature of this illness, the dengue virus has become a significant global health issue. India in particular contributes to about one-third of the total global burden (Bhatt et al., 2013), with a total of 232,425 cases reported in the year 2024 alone (World Health Organization, 2025a). The disease is epidemiologically challenging and clinically complex due to the rapidly evolving nature of the virus, which has given rise to four antigenically distinct yet related serotypes (DENV-1, DENV-2, DENV-3, and DENV-4) (Yung et al., 2015). Infection with a different DENV serotype in a previously exposed individual may lead to a phenomenon known as antibody-dependent enhancement (ADE), which can cause more severe disease and increased mortality (Aynekulu Mersha et al., 2024). This added complexity highlights the need for diagnostic tools which are highly serotype-specific and are able to detect regionally specific isolates.

From a public health perspective, accurate and sensitive diagnostics are indispensable for timely treatment and effective surveillance. A major challenge for the surveillance of infectious diseases is the lack of standardisation across testing laboratories, which complicates comparison and subsequent analysis of epidemiological data, leading to difficulties in improving disease management (Baylis et al., 2019). Hence, a universally accepted standard for biological testing is essential.

To address the need for standardisation of diagnostic tests, the US Centers for Disease Control and Prevention (CDC) collaborated with the World Health Organization (WHO) to establish the first international nucleic acid amplification test (NAAT)-based reference reagents (RRs) for all four dengue serotypes (Añez et al., 2017). These reference reagents serve as the primary reference materials for NAAT-based testing of dengue virus internationally, and have been assigned a Units/mL value through a large-scale, multi-laboratory study. Because of the genetic diversity among the four serotypes and the evolving understanding of the virus, WHO established these materials as Reference Reagents rather than International Standards; their unitage is therefore expressed in arbitrary Units per millilitre (U/mL) rather than International Units per millilitre (IU/mL). All values reported in this study are expressed in U/mL as well and are traceable to these WHO Reference Reagents. These have created a benchmark that can be used to normalise RT-qPCR results for test samples globally. However, these WHO reference reagents are available in limited quantities and represent only a few specific isolates (Añez et al., 2017), thus failing to account for the vast genetic diversity of these viruses in various local regions, including India. These drawbacks underline the need for country-specific secondary reference reagents calibrated to the WHO primary reference reagents.

For manufacturers the relevance is procurement rather than market access: WHO prequalification is used by United Nations agencies, donor agencies and some low- and middle-income countries to guide IVD procurement, and one of the principles governing eligibility is whether a product is appropriate for use in resource-limited settings (World Health Organization, 2025b). Assays calibrated against a WHO standard, or against a secondary standard traceable to it, report results on a common scale that can be compared across assays (Baylis et al., 2019). An indigenous secondary reagent brings that calibration within routine reach of Indian manufacturers and laboratories, which has until now depended on internationally held material in limited supply.

In order to bridge these gaps, we developed and characterised Secondary Reference Reagents for the four DENV serotypes, manufactured locally using Indian isolates. These are also calibrated against, and hence directly traceable to, the WHO Primary Reference Reagents. Following WHO guidelines for the manufacture of biological reference materials (World Health Organization, 2017), our approach entailed: (1) the propagation of Indian DENV isolates via cell culture to generate high-titre stocks; (2) physical inactivation with verification of complete viral inactivation via a serial passage assay; (3) whole-genome sequencing to establish the genotype, lineage and genomic integrity of each preparation; (4) assessment of fill homogeneity and of stability under defined storage conditions; and (5) multi-laboratory validation to confirm assay harmonisation, commutability, and the standards’ effectiveness in normalising inter-laboratory variability in NAAT-based diagnostics.

## Materials and Methods

### Sourcing and characterisation of viral material

Indigenous dengue-positive clinical samples were sourced, and the serotype identities of the supplied samples were confirmed via RT-qPCR prior to use and cross-verified with the serotype data provided. All four source specimens were human serum collected in India; the specimen type, country and year of collection for each reagent are given in Supplementary Table S4 and in the corresponding GenBank records. Primary reference reagents for DENV-1, DENV-2, DENV-3 and DENV-4 were obtained from the US-FDA, who manufactured the standards in collaboration with WHO (Añez et al., 2017). These standards were stored at ≤ −70 °C post-reconstitution, in aliquots to preserve integrity.

### Virus propagation

The DENV-1, DENV-2 and DENV-3 viruses were propagated in *Aedes albopictus* C6/36 cells, a permissive cell line for dengue replication. Cells were cultured in Dulbecco’s Modified Eagle Medium (DMEM; HiMedia AT066-10XL) with 10% certified fetal bovine serum (United States origin; 16000044). A dengue-positive sample was added to a C6/36 cell monolayer that had reached approximately 70% confluency. The culture was incubated for 2.5 h at 28 °C to allow viral adsorption. Following this, the inoculum-containing medium was removed and replaced with fresh culture medium, and cells were incubated for 72–120 h at 28 °C to allow viral replication to proceed. Virus was serially propagated in C6/36 cells for three to five passages to generate high-titre working stocks, with culture supernatant assessed for viral titre at each passage. The infected culture supernatant was harvested and clarified by centrifugation at 300 × g for 5 min followed by filtration through a 0.45-µm sterile filter to remove cellular debris. The DENV-4 virus was grown on the Vero E6 cell line at 37 °C and harvested using the same protocol.

### RNA extraction

RNA extraction was performed as modified from the manufacturer’s instructions (NeoDx, catalogue no. NDX-RNA-021). Viral reference material was retrieved from ≤ −70 °C storage and thawed on ice. A 100-µL aliquot of virus supernatant was combined with an equal volume of nuclease-free water in a sterile microcentrifuge tube. Lysis solution (200 µL) was added and the mixture vortexed thoroughly to ensure complete homogenisation, then incubated at room temperature for 10 min with brief vortexing at 3-min intervals. Molecular-grade ethanol (200 µL) was added and mixed well to create binding conditions favourable for RNA adsorption to the silica membrane. The entire volume was transferred to a silica-membrane spin column and centrifuged, and the flow-through discarded. Bound RNA was washed by applying 500 µL of wash buffer, centrifuging and discarding the flow-through; this wash step was repeated once with fresh buffer. Purified RNA was eluted by adding 50 µL of nuclease-free water directly to the membrane centre, incubating at room temperature for 10 min, and centrifuging into a fresh collection tube.

### One-step RT-qPCR

Purified RNA samples, master mix and primer-probe sets were thawed on ice. A primer-probe mix was prepared by combining forward and reverse primers with a serotype-specific fluorogenic probe in nuclease-free water. Several primer and probe sequences were tested (Malik et al., 2025), and the primer-probe sets used to characterise the reagents were taken from a published CDC assay (Santiago et al., 2013; Table 1). All probes were tagged with a FAM fluorophore and BHQ quencher. Reactions were assembled in a 96-well plate using TaqPath 1-Step Multiplex Master Mix (catalogue no. A28525), with each well containing master mix, primer-probe mix, and either test RNA or nuclease-free water for negative controls. Final concentrations of primers and probes were 0.4 µM and 0.25 µM respectively. The plate was sealed, briefly centrifuged to remove air bubbles, and loaded into a Bio-Rad CFX96 Touch Real-Time PCR Detection System. Thermal cycling was: 25 °C for 30 s; 53 °C for 20 min; 95 °C for 2 min; then 45 cycles of 95 °C for 10 s and 58 °C for 30 s. Quantification cycle (Cq) values were exported for each reaction upon completion of the run. WHO primary standards were processed identically to test samples using the same extraction and RT-qPCR protocol, to enable direct comparison of Cq values and calculation of relative titre and U/mL assignments.

**Table 1.**
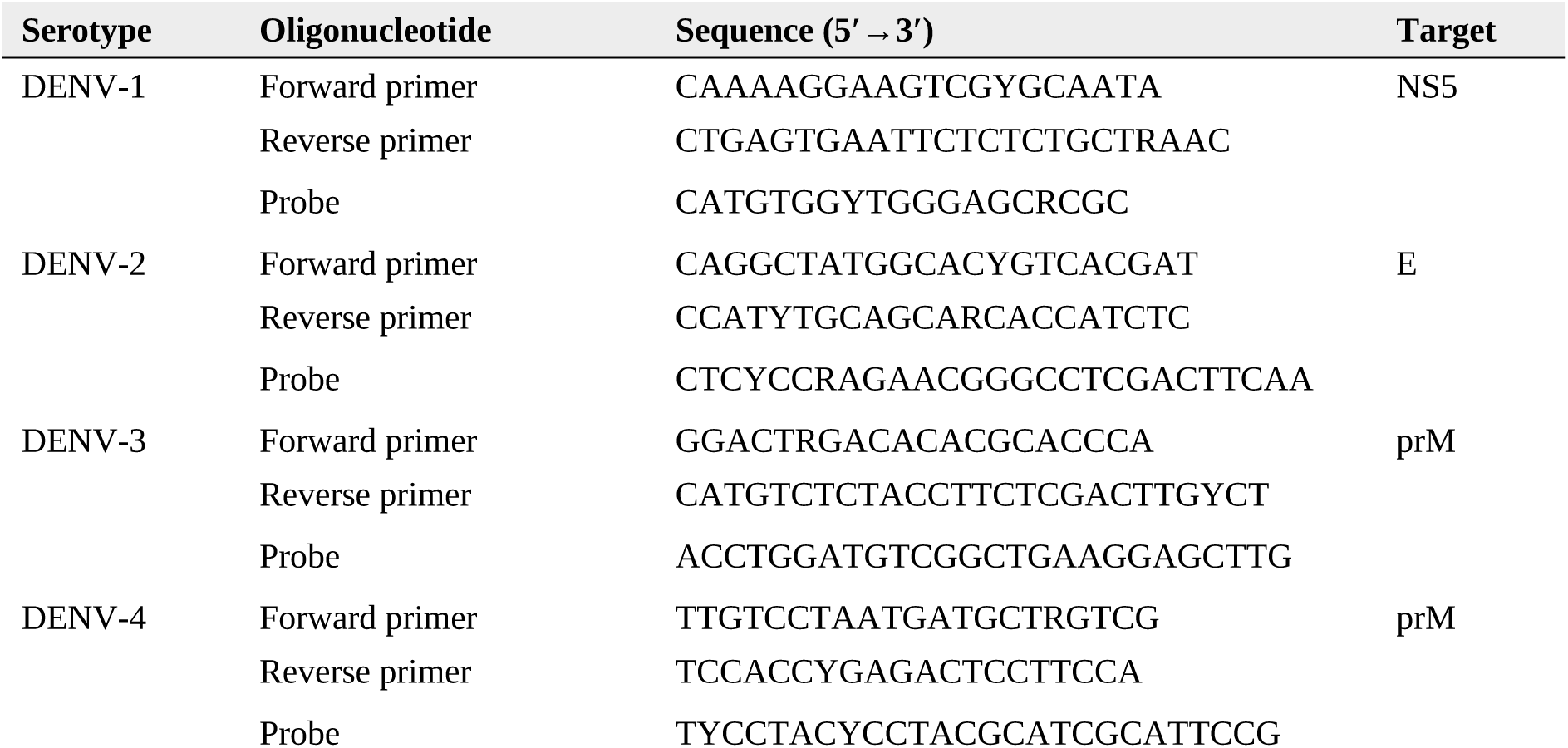
Primer and probe sequences for each serotype, adapted from Santiago et al. (2013).

### Viral inactivation assessment

Before formulation, the cultured viral supernatant was heat-inactivated at 60 °C for 1 h. Complete inactivation was confirmed by serial passage. Inactivated material was inoculated onto the cell line used to propagate that serotype, C6/36 for DENV-1 to DENV-3 and Vero E6 for DENV-4, with 1 h adsorption, and carried through three consecutive passages by transferring 10% of the spent medium onto fresh monolayers. Cells were sampled at 24 h and 5 days after each infection for RNA extraction and RT-qPCR. An equivalent titre of non-inactivated virus was passaged in parallel as a positive control. Viral RNA was scored as not detected where the Cq exceeded 37 (undetermined), and inactivation was deemed complete where no viral RNA was detected at any passage (Supplementary Table S3).

### Formulation and aliquoting

The secondary reference reagent was formulated in a buffer matrix designed to stabilise viral RNA and maintain titre over extended storage. The buffer composition was 10 mM Tris-HCl (pH 7.4), 0.5% (w/v) human serum albumin and 1% (w/v) D-(+)-trehalose dihydrate. This formulation is based on the buffer matrix used for the First WHO International Standard for SARS-CoV-2 RNA (Bentley et al., 2020). The cultured viral supernatant was diluted in the buffer matrix to a target concentration calculated to fall within the linear range of the WHO Primary Reference Reagent for each serotype. Screw-cap tubes of 2 mL were labelled with a codified reference reagent name and storage instructions; the codified names were DEN1/09/25-BLSD1 (DENV-1), DEN2/05/25-BLSC2 (DENV-2), DEN3/03/26-BLSC3 (DENV-3) and DEN4/03/26-BLSC4 (DENV-4). A fill volume of 1 mL of formulated virus was dispensed into each vial. The vials were capped and transferred immediately to ≤ −70 °C for long-term storage.

### Whole-genome sequencing and genome analysis

Paired-end 2 × 151 nt sequencing was performed on an Illumina NovaSeq platform with unique dual indexes. Ribosomal RNA depletion used probes designed against *Drosophila* rRNA for the DENV-1 to DENV-3 libraries, which rely on the conservation of insect rRNA to act as a cross-reactive proxy for the *Aedes albopictus* background of the C6/36 cell line, and a human rRNA depletion kit for the DENV-4 library, which was grown in Vero E6 (*Chlorocebus sabaeus*) cells. Libraries yielded 15.1–29.0 million read pairs per sample.

Raw sequencing reads were quality-filtered using fastp (Chen et al., 2018), mapped against dengue virus serotype and host reference genomes using Bowtie 2 (Langmead and Salzberg, 2012), and alignment files were processed using SAMtools (Danecek et al., 2021). Consensus genomes were generated and refined using SAMtools consensus, while genotype and lineage assignments were performed using the Genome Detective Dengue Virus Typing Tool v4.6 (Vilsker et al., 2019) and Nextclade v3.24.0 (Aksamentov et al., 2021) under the global dengue lineage nomenclature (Hill et al., 2024). Phylogenetic analysis was conducted using MAFFT v7.526 (Katoh and Standley, 2013) for sequence alignment and FastTree v2.2 (Price et al., 2010) for tree inference under a generalised time-reversible model. The reference panel for each serotype comprised one or more representatives of each recognised genotype of that serotype, the sylvatic lineage where one was available, and the RefSeq prototype, with preference given to recent Indian and South Asian isolates; the sylvatic lineage was used as the outgroup. Genotype assignments for the reference panel sequences were verified separately with the Genome Detective Dengue Virus Typing Tool v4.7, the version current at the time of that check.

The primer-probe sets for each dengue serotype used in the CDC DENV-1–4 real-time RT-PCR assay (Santiago et al., 2013) were located in each refined genome by exact and mismatch-tolerant search, accounting for the degenerate bases at certain positions. A threshold of 2% was used to distinguish a genuine minor variant from sequencing error at the depths obtained.

### Homogeneity assessment

Homogeneity of both the physical and the biological content of the filled vials was evaluated, as recommended for secondary reference materials calibrated to WHO International Standards (World Health Organization, 2017). Six vials per serotype-specific lot, two each from the beginning, middle and end of the filling run, were withdrawn, corresponding to approximately 5% of each 100–120 vial lot and exceeding the 1–2% minimum sampling fraction recommended for batches of this size (World Health Organization, 2017). Each vial was weighed before and after filling to determine net fill weight, and its RNA content was determined in triplicate by RT-qPCR as described above. Because the quantification cycle is a linear function of log₁₀ template concentration, between-vial variability was expressed as the log₁₀ relative potency of each vial referenced to its own batch mean; this is a within-batch relative measure and is therefore independent of the calibration constants used for absolute unitage assignment.

### Potency estimation through collaborative study

Candidate reference reagents for DENV-1 to DENV-4 and the WHO primary reference material were distributed to six laboratories. Coded aliquots were supplied with a description of the material but without the candidate unitage, to prevent bias. Each laboratory calibrated the candidate reagent against the WHO reference material using its own nucleic acid extraction chemistry and amplification assay, testing the candidate in triplicate against a standard curve prepared from the WHO reference material. Participating laboratories used either a Bio-Rad CFX96 or an Applied Biosystems QuantStudio 5 real-time PCR instrument.

Standard curves were prepared by serial dilution of the WHO primary reference material. Dilution was continued until the highest dilution approached a quantification cycle of 35 to 37, so the number of calibration points differs between serotypes. The dilution at which each laboratory assayed the candidate reagent was chosen by that laboratory. Runs were accepted on the basis of calibration linearity, a coefficient of determination above 0.97 being required across the dilution series.

Potency was obtained by interpolating the mean quantification cycle of the candidate reagent onto the laboratory’s own standard curve, fitted as a linear regression of quantification cycle on log₁₀ potency, and correcting for the dilution at which the candidate had been assayed. This gave one potency estimate per laboratory per serotype, expressed as log₁₀ U/mL. The value assigned to each serotype is the arithmetic mean of the six laboratory estimates on the log₁₀ scale, back-transformed to U/mL. Variation between laboratories is reported as the standard deviation of the log₁₀ estimates and the geometric coefficient of variation, %GCV = √(e^((SD·ln10)²)^ − 1) × 100, following Fares-Gusmao et al. (2022). Confidence intervals were computed on the log₁₀ scale as the mean ± t(0.975, df = 5) × the standard error of the mean, then back-transformed.

### Thermal stability and accelerated degradation

Vials from a single fill batch of each reference reagent were stored at −20, 4, 25 and 37 °C for thermal stability assessment; vials held at or below −70 °C, the recommended storage condition, provided the reference state. Three vials of each serotype were withdrawn from each temperature after 24 h and 1, 2, 4 and 8 weeks. The reagents are ready-to-use liquid preparations and were thawed and assayed directly. At each time interval, viral RNA was extracted and analysed by RT-qPCR as described above. Potency was derived for each vial from its quantification cycle relative to the mean quantification cycle of the ≤ −70 °C material, using the calibration established during value assignment, and is expressed as log₁₀ U/mL.

### Ethical approval and biosafety

This research was conducted at NCBS with ethical approval from the NCBS Institutional Human Ethics Committee (ref. no. NCBS-35-IHEC/12.11.2024/LS-2(N)/4). All work with viral materials was conducted in a BSL-2 facility under approved protocols (IBSC reference number TFR:NCBS:46IBSC/LS/6/N). Viral inactivation was verified prior to use of the material outside restricted facilities, as detailed in the Viral inactivation assessment section.

## Results

### Confirmation of viral inactivation

Heat-inactivated material for all four serotypes gave no detectable viral RNA at 24 h or 5 days after infection across three consecutive passages, whereas an equivalent titre of non-inactivated virus was detected at every passage (Supplementary Table S3). The filled reagents therefore contain no replication-competent virus.

### Characterisation of the virus strains by whole-genome sequencing

Near-complete genome sequences were recovered for all four reference reagents at 1.05 × 10⁵ to 4.38 × 10⁵-fold mean depth, with 99.42–99.96% of positions called, and each carried a single uninterrupted polyprotein open reading frame of the length expected for its serotype (Supplementary Table S1). Every reagent was found to be monotypic: more than 99.7% of dengue-assigned reads matched the intended serotype, and non-target serotype in the filled vials was bounded at ≤ 0.0045% of genome copies by serotype-specific RT-PCR (Supplementary Note S1).

Genotype and lineage assignments under the global dengue lineage nomenclature (Hill et al., 2024) were DENV-1 genotype III, lineage 1III_A; DENV-2 genotype II (Cosmopolitan), lineage 2II_F.1.1; DENV-3 genotype III, lineage 3III_B.3; and DENV-4 genotype I, lineage 4I_B.1. Each reagent was assigned independently with the Genome Detective Dengue Virus Typing Tool v4.6 and with Nextclade, and both tools agreed for all four (Figure 1; Table 2; Supplementary Figure S2). Three of the four reagents are most closely related to genomes reported from India since 2015, at 98.0–99.1% nucleotide identity. All four were derived from human serum specimens collected in India (Supplementary Table S4). These materials therefore represent locally circulating virus rather than the historical prototype strains on which the WHO primary reference reagents are based.

**Figure 1.**
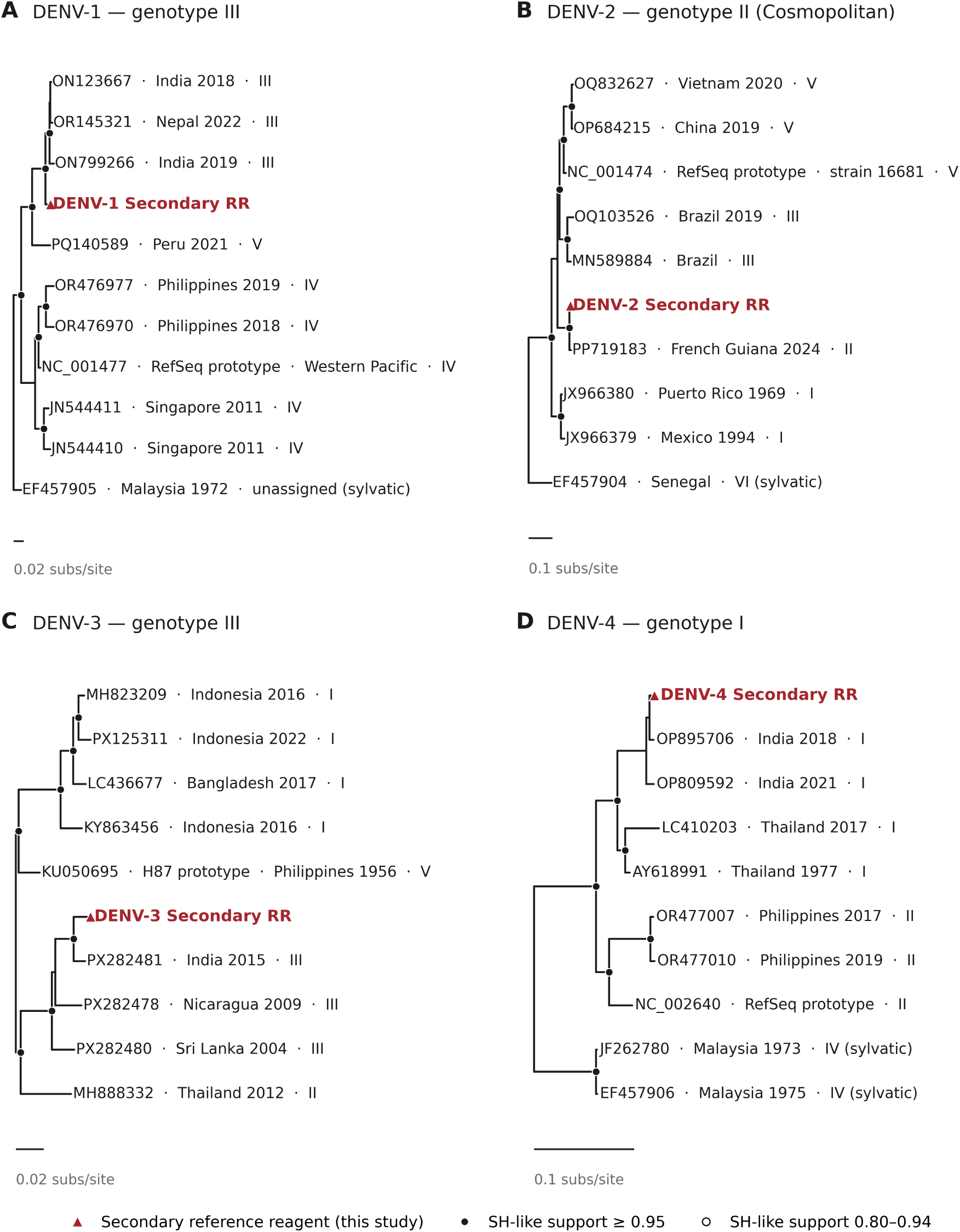
Phylogenetic placement of the four DENV secondary reference reagents. Maximum-likelihood phylogenies of near-complete genome sequences for (A) DENV-1, (B) DENV-2, (C) DENV-3 and (D) DENV-4, inferred with FastTree under a generalised time-reversible model from MAFFT alignments of each refined consensus genome with a curated reference panel spanning the recognised genotypes of that serotype, including sylvatic lineages and the RefSeq prototype. The secondary reference reagent is marked by a filled triangle and bold type in a different colour. Trees are rooted on the sylvatic lineage (A, B, D); no sylvatic DENV-3 genome is available, so panel C is midpoint-rooted. Filled circles denote SH-like local support of at least 0.95 and open circles 0.80–0.94; unmarked nodes fall below 0.80. Reference tips are labelled with GenBank accession, country and year of isolation, and genotype; reference genotypes follow the global dengue lineage nomenclature (Hill et al., 2024) as assigned by the Genome Detective Dengue Virus Typing Tool v4.7. Scale bars indicate nucleotide substitutions per site and differ between panels.

**Table 2.**
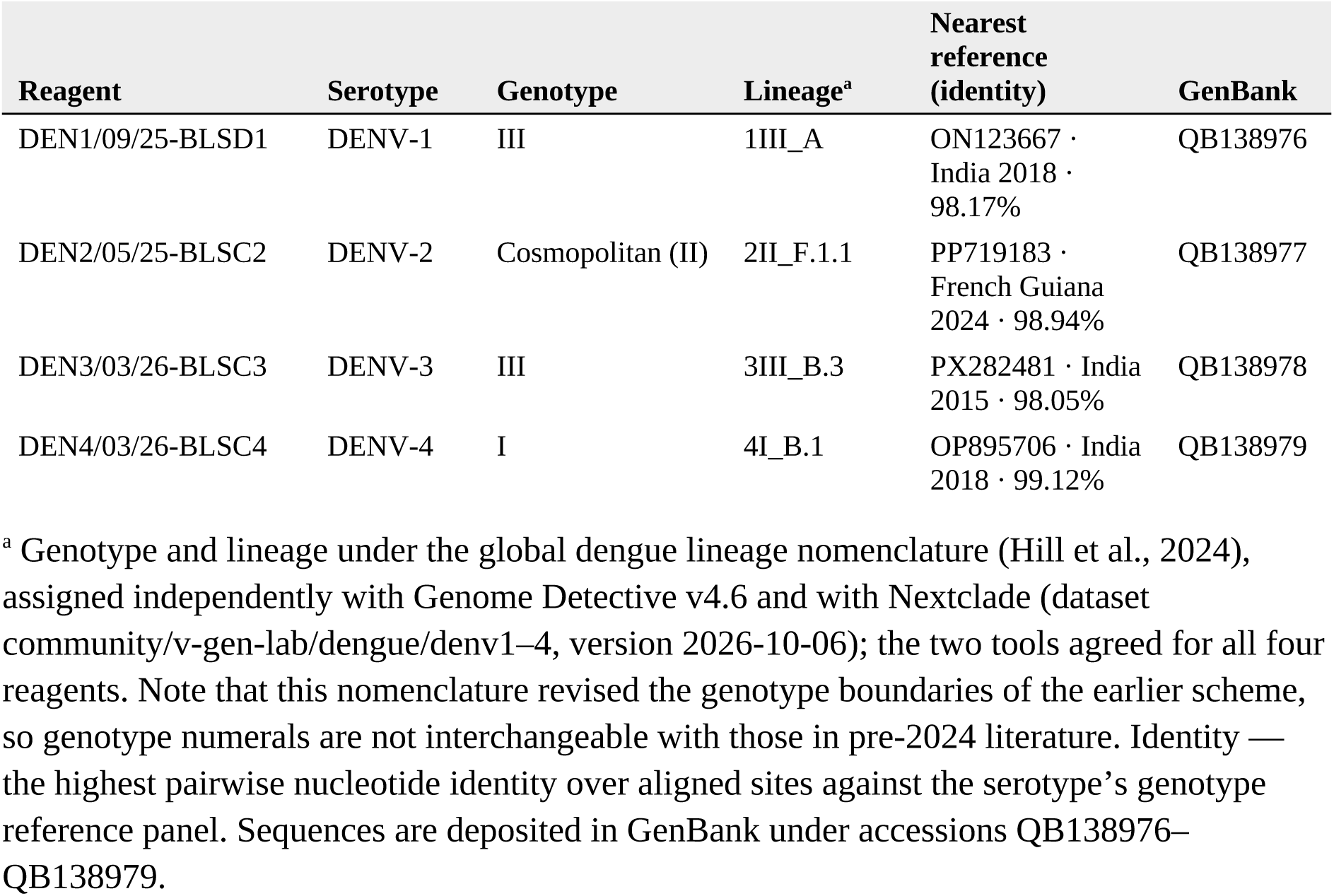
Genomic characterisation of the four DENV secondary reference reagents.

The twelve oligonucleotide binding sites of the CDC DENV-1–4 real-time RT-PCR assay (Santiago et al., 2013; Table 1) were conserved in the corresponding reagent genomes. Eight matched exactly; the remainder differed at one to four positions, none of them within the 3′-terminal five nucleotides that govern primer extension, and only one of the 273 assay-covered positions carried a sub-consensus variant above the 2% threshold, at 2.4%; at that position 97.6% of templates carry the consensus base (Supplementary Figure S1; Supplementary Note S1). Consensus genomes are deposited in GenBank under accessions QB138976 (DENV-1), QB138977 (DENV-2), QB138978 (DENV-3) and QB138979 (DENV-4).

### Homogeneity of the filled lots

Mean net fill weights were 1.025–1.061 g, with coefficients of variation of 0.40–0.67% (Table 3). Between-vial standard deviations of log₁₀ relative potency were 0.050 (DENV-1), 0.072 (DENV-2), 0.041 (DENV-3) and 0.074 (DENV-4), corresponding to geometric coefficients of variation of 9.9–18.6% (Table 3). All twenty-four vial means fell within their batch mean ± 2 SD, and potency showed no trend across the filling sequence (Figure 2), indicating dispersion about a stable mean rather than drift attributable to settling or progressive dilution of the bulk. The magnitude of this dispersion approached the value expected from the inherent variability of the assay itself: the within-vial replicate standard deviations were 0.059–0.078 log₁₀, which for triplicate measurement predicts a between-vial standard deviation of 0.034–0.045 log₁₀ even in the complete absence of filling heterogeneity. Each lot was accordingly considered homogeneous and suitable for release.

**Figure 2.**
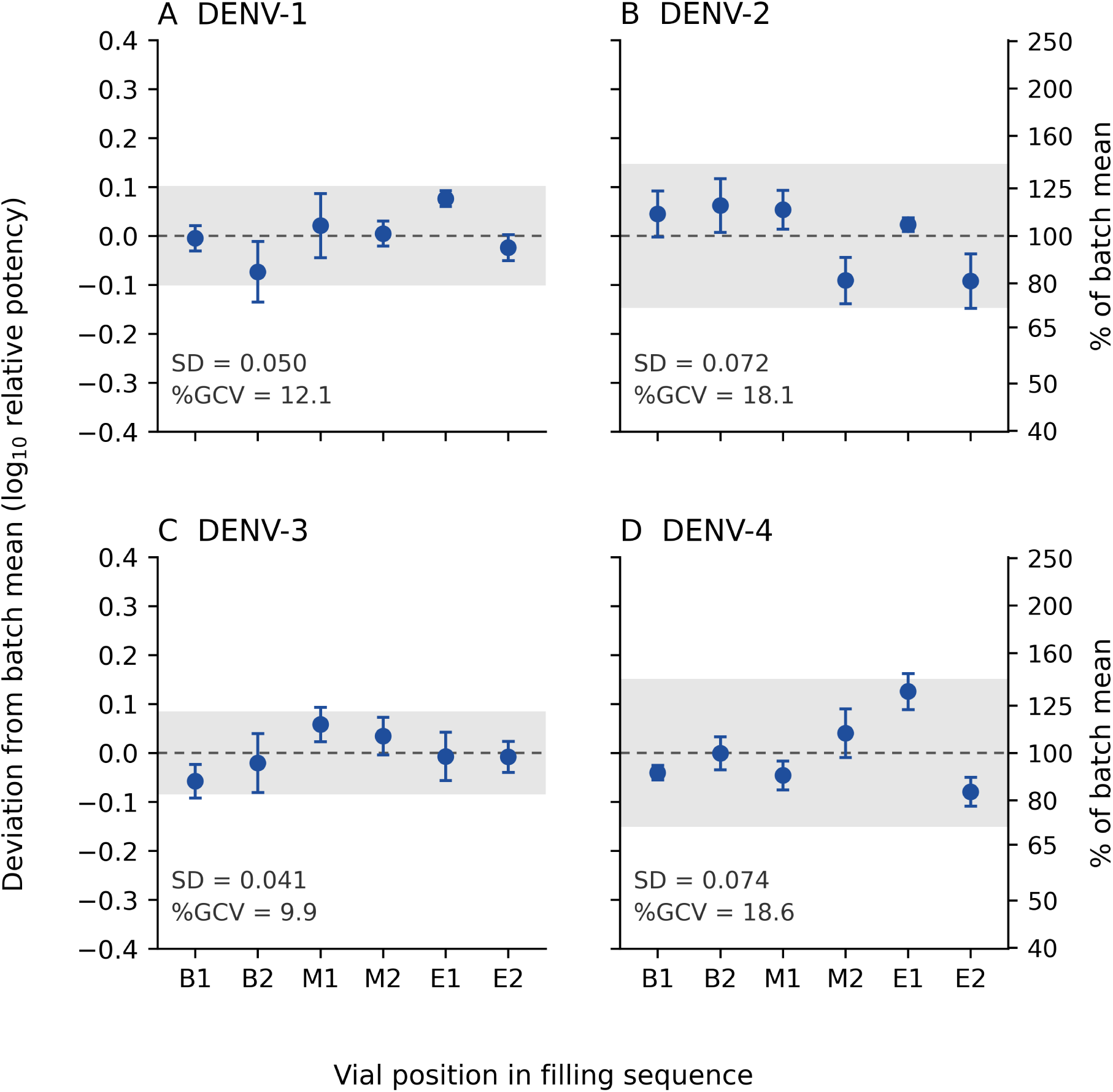
Vial-to-vial uniformity across the filling sequence of the DENV-1–4 reference reagent lots. Panels A–D show DENV-1 to DENV-4 respectively. B1 and B2, M1 and M2, and E1 and E2 denote vials drawn from the beginning, middle and end of the filling sequence. Each point is the mean of three replicate RT-qPCR measurements, expressed as the deviation in log₁₀ relative potency from the batch mean; error bars indicate the SEM of the three replicates. The dashed line marks the batch mean and the shaded band spans ± 2 SD of the six vial means for that lot. The y-axis spans ± 0.4 log₁₀ in all panels; the right-hand axis, drawn on panels B and D, gives the equivalent percentage of the batch mean and applies to all four panels. The shaded band describes the dispersion of the six vial means, not of individual replicate measurements, so a single error bar may extend beyond it.

**Table 3.** Physical and biological homogeneity of the DENV-1–4 secondary reference reagent lots.

| **Serotype** | **Net fill weight, mean (g)** | **Net fill weight, %CV** | **SD** | **2 SD** | **%GCV** | **Range (% of mean)** |
|---|---|---|---|---|---|---|
| DENV-1 | 1.025 | 0.40 | 0.050 | 0.099 | 12.1 | 84.4–119.2 |
| DENV-2 | 1.040 | 0.64 | 0.072 | 0.144 | 18.1 | 80.8–115.4 |
| DENV-3 | 1.051 | 0.60 | 0.041 | 0.082 | 9.9 | 87.6–114.4 |
| DENV-4 | 1.061 | 0.67 | 0.074 | 0.148 | 18.6 | 83.3–133.5 |

Six vials per lot (n = 6) were sampled across the filling sequence and each assayed in triplicate. Net fill weight is the difference between the filled and empty vial weights. SD, 2 SD, %GCV and Range refer to biological homogeneity, expressed as log<sub>10</sub> relative potency. SD is the standard deviation of the six vial mean log<sub>10</sub> relative potencies, each referenced to the batch mean; %GCV is the corresponding geometric coefficient of variation, calculated as (10<sup>SD</sup> − 1) × 100. Range gives the lowest and highest vial mean as a percentage of the batch mean. Relative potency was derived from ΔCq assuming 100% amplification efficiency. Values describe the observed dispersion of vial means and are not corrected for analytical variance. All calculations used unrounded data.

### Multi-laboratory value assignment

Potency estimates from the six laboratories are shown in Table 4 and Figure 3. The assigned values were 154,657 U/mL for DENV-1 (mean 5.19 log₁₀ U/mL; SD 0.280; %GCV 72), 136,339 U/mL for DENV-2 (5.13 log₁₀ U/mL; SD 0.189; %GCV 46), 29,992 U/mL for DENV-3 (4.48 log₁₀ U/mL; SD 0.180; %GCV 43) and 45,874 U/mL for DENV-4 (4.66 log₁₀ U/mL; SD 0.292; %GCV 75). Individual laboratory estimates spanned 4.86–5.59 log₁₀ U/mL for DENV-1, 4.90–5.40 for DENV-2, 4.28–4.73 for DENV-3 and 4.30–5.03 for DENV-4, corresponding to 5.4-, 3.2-, 2.8- and 5.4-fold ranges respectively. Agreement between laboratories was closest for DENV-2 and DENV-3 and widest for DENV-1 and DENV-4, with every serotype contained within a span of 0.73 log₁₀ or less. Every laboratory estimate fell within two standard deviations of the assigned value for all four serotypes, and no laboratory returned estimates that were consistently high or consistently low across the panel, indicating that the dispersion observed reflects the combined analytical variability of independently performed assays rather than systematic bias attributable to any one participant.

**Figure 3.**
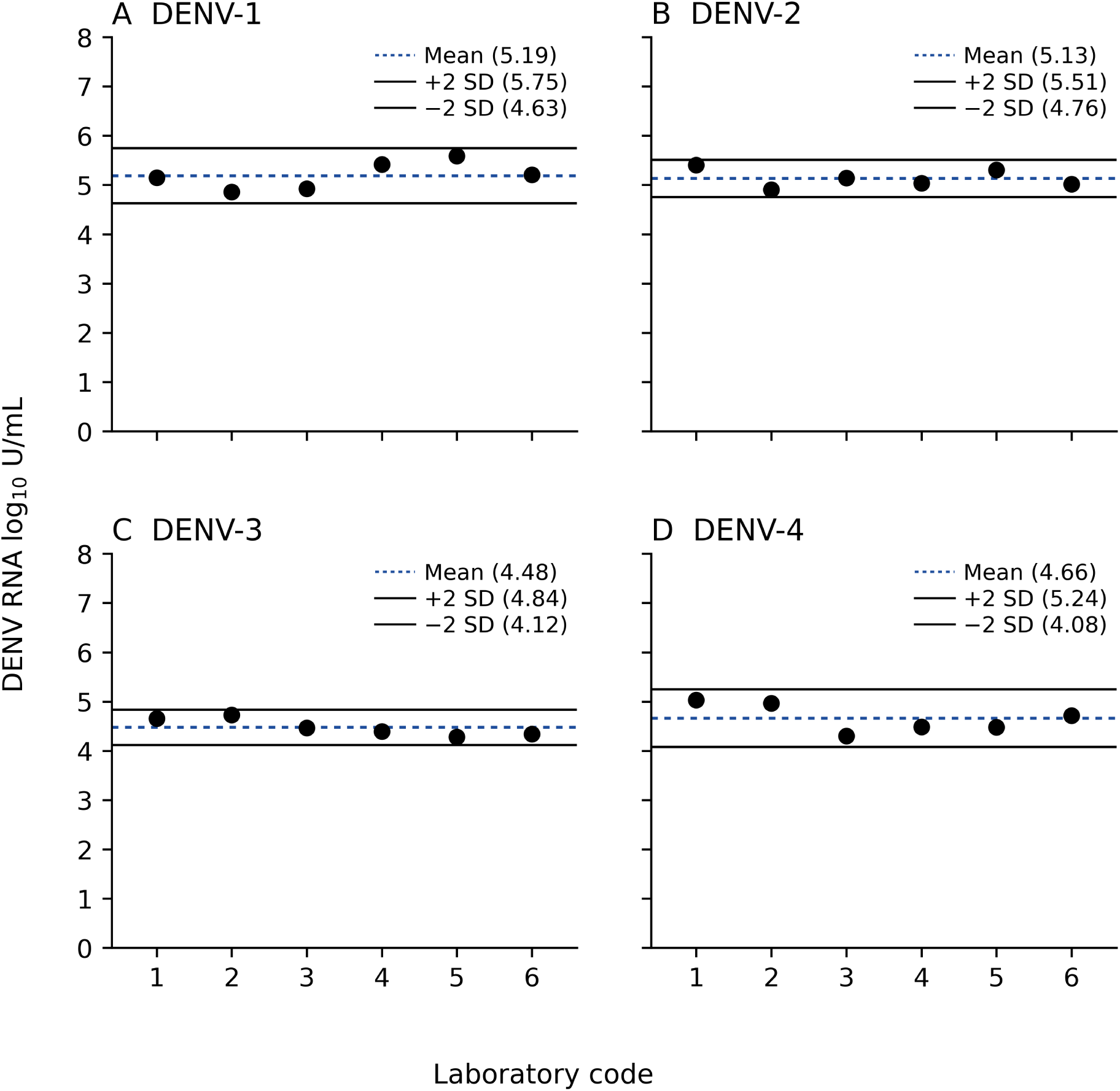
Estimated potency values of the candidate DENV-1–4 Reference Reagents as determined by six independent laboratories. Results are reported in log₁₀ U/mL. The horizontal dashed line represents the overall mean; solid horizontal lines represent the mean ± two standard deviations (2 SD). Laboratory codes are arbitrary and do not correspond across serotypes.

**Table 4.** Potency estimates for the candidate reference reagents, by laboratory. Values are log₁₀ U/mL unless otherwise stated.

| **Laboratory code** | **DENV-1** | **DENV-2** | **DENV-3** | **DENV-4** |
|---|---|---|---|---|
| 1 | 5.15 | 5.40 | 4.66 | 5.03 |
| 2 | 4.86 | 4.90 | 4.73 | 4.96 |
| 3 | 4.92 | 5.14 | 4.47 | 4.30 |
| 4 | 5.42 | 5.03 | 4.39 | 4.48 |
| 5 | 5.59 | 5.31 | 4.28 | 4.48 |
| 6 | 5.21 | 5.02 | 4.34 | 4.71 |
| **Mean** | **5.19** | **5.13** | **4.48** | **4.66** |
| SD | 0.280 | 0.189 | 0.180 | 0.292 |
| %GCV | 72 | 46 | 43 | 75 |
| **Assigned value (U/mL)** | **154,657** | **136,339** | **29,992** | **45,874** |
| 95% CI (log<sub>10</sub> U/mL) | 4.90–5.48 | 4.94–5.33 | 4.29–4.67 | 4.36–4.97 |
| 95% CI (U/mL) | 78,618–304,244 | 86,361–215,242 | 19,435–46,281 | 22,672–92,823 |

SD, standard deviation. %GCV, geometric coefficient of variation = √(e<sup>((SD·ln10)²)</sup> − 1) × 100. 95% CI computed on the log<sub>10</sub> scale as mean ± t(0.975, df = 5) × SEM, then back-transformed. Laboratory codes are arbitrary and do not correspond across serotypes.

### Thermal stability of the reference reagents

Reagents were held at −20, 4, 25 and 37 °C for up to eight weeks and compared against material stored at the recommended condition of ≤ −70 °C, whose potency is the value assigned to that reagent in the collaborative study (Figure 4; Supplementary Table S2). Stability studies showed good stability for all four serotypes at −20 °C, with no decrease beyond 0.04 log₁₀ U/mL — within assay variability — relative to the assigned value at any interval up to the tested 8 weeks. Accelerated degradation studies showed limited degradation at 4 °C, with maximum declines of 0.22 log₁₀ U/mL at 8 weeks. At 25 °C potency was unchanged after one week and declined thereafter; at 37 °C decline was apparent from one week for DENV-1 and DENV-4 and from two weeks for DENV-2 and DENV-3; by 8 weeks the potency for both conditions had fallen by more than 2 log₁₀ U/mL in all four serotypes, corresponding to retention of less than 1% of the assigned potency. Degradation was closely comparable across the four serotypes at −20 and 25 °C, and small for all four at 4 °C, where the eight-week decline ranged from 0.05 to 0.22 log₁₀. At 37 °C the four diverged, DENV-4 declining fastest over the first four weeks and DENV-3 retaining the most potency by eight weeks. Based on these data, we recommend −20 °C for up to eight weeks and temperatures at or below −70 °C for longer-term storage.

**Figure 4.**
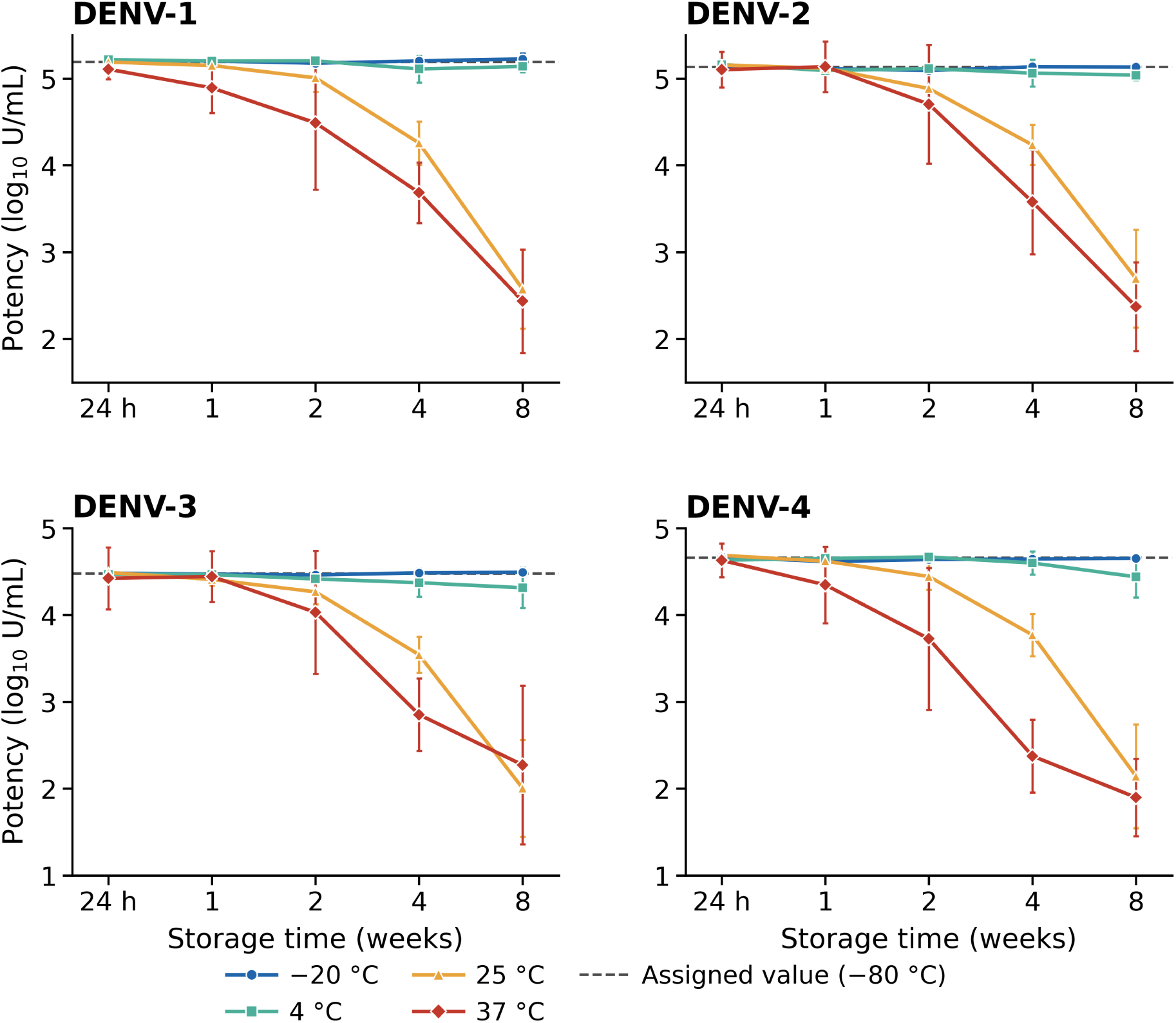
Thermal stability of the DENV-1–4 reference reagents. Vials were stored at −20, 4, 25 and 37 °C and analysed after 24 h and 1, 2, 4 and 8 weeks: (A) DENV-1, (B) DENV-2, (C) DENV-3, (D) DENV-4. Results are shown in log₁₀ U/mL; points are means and error bars represent ± SD. The dashed line represents the assigned value of each reagent, that is, the potency of material held at ≤ −70 °C.

## Discussion

Indigenous secondary reference reagents for all four dengue virus serotypes were manufactured from Indian clinical isolates, characterised at the genomic level, assessed for fill homogeneity and thermal stability, and calibrated against the WHO primary reference reagents in a six-laboratory collaborative study. Each reagent carries a traceable U/mL value, and the materials are available for distribution to diagnostic and surveillance laboratories from the C-CAMP InDx facility, Bengaluru (accredited to ISO/IEC 17025).

The decision to characterise each preparation by whole-genome sequencing addresses a limitation of the existing international materials. The WHO reference reagents were prepared from a small number of isolates that do not represent the diversity of virus circulating in South and Southeast Asia, and the genotype of a reference preparation matters for a serotype-specific amplification assay. Three of the four reagents described here are most closely related to genomes reported from India since 2015, and all four were assigned concordantly by two independent implementations of the current global lineage nomenclature (Hill et al., 2024). Sequencing also provides a direct check of diagnostic relevance. All twelve oligonucleotide binding sites of the widely used CDC DENV-1–4 assay (Santiago et al., 2013) were characterised against the reagent genomes: eight matched exactly, and four carried one to four mismatches, none within the 3′-terminal five nucleotides. One of the 273 assay-covered positions carried a sub-consensus variant above the 2% threshold, at 2.4%, at the third base from the 3′ terminus of the DENV-4 forward primer. Per-oligonucleotide positions are given in Supplementary Figure S1, and the deposited genomes allow any other primer set to be evaluated in the same way.

Inter-laboratory agreement compares favourably with that reported for comparable WHO-calibrated secondary standards. In the collaborative study establishing secondary standards for hepatitis E virus, quantitative assays returned standard deviations of 0.27 and 0.34 log₁₀, corresponding to geometric coefficients of variation of 69% and 92% (Fares-Gusmao et al., 2022). The values of the DENV-1 and DENV-4 reagents reported here (SD 0.280 and 0.292; %GCV 72 and 75) fall between those two values, and the values reported for DENV-2 and DENV-3 (SD 0.189 and 0.180; %GCV 46 and 43) are appreciably smaller than both. As reported above, no participant was consistently high or low across the panel and every estimate fell within two standard deviations of the assigned value. Dispersion of this magnitude is expected where each laboratory applies its own extraction chemistry, master mix and instrument, and is the variability that a common calibrant is intended to make visible and correctable.

Fill homogeneity was correspondingly high: the between-vial standard deviations stand against a dispersion of 0.034–0.045 log₁₀ predicted from replicate measurement variability alone. The observed vial-to-vial dispersion therefore approached the baseline set by the assay itself, and no trend was detectable across the filling sequence; physical fill weights were uniform to within 0.40–0.67% CV. On this evidence it was concluded that the filling process contributed little beyond analytical variability, and each lot was released as homogeneous.

The reagents are supplied as ready-to-use liquid preparations, and the stability data should be read in that light. At −20 °C no loss of potency was detectable over the eight weeks tested, and at 4 °C the maximum decline was 0.22 log₁₀ U/mL; both conditions are comfortably adequate for the shipping and short-term handling a national distribution programme requires. Degradation at 25 and 37 °C was substantial by eight weeks, as expected for un-lyophilised viral RNA. The comparator materials in this literature are lyophilised and accordingly more robust to ambient excursion. The Zika RNA reference reagents lost less than 7% after 14 days at temperatures up to 45 °C (Fares-Gusmao et al., 2018), and the HEV secondary standards showed a less than ten-fold decrease only at 45 °C after two weeks (Fares-Gusmao et al., 2022). The liquid format of the DENV reference reagents has reduced robustness in that regard, but also removes one source of user error by taking away the manual reconstitution step. For laboratories with reliable −20 °C storage (a group that includes the great majority of the intended Indian user base) this is a favourable trade. Lyophilisation remains the obvious route to a longer shelf life and wider ambient tolerance should broader distribution require it. Both formats have precedent for these very materials: the collaborative study that established the WHO dengue reference reagents prepared two candidate sets for each serotype, one liquid-frozen and one lyophilised, and WHO established the lyophilised set (Añez et al., 2017). Real-time stability monitoring at the recommended storage condition is continuing, and a shelf life will be stated once those data mature.

A point of nomenclature bears restating because it governs how these values may be used. WHO established the dengue materials as Reference Reagents rather than International Standards, on account of the genetic diversity among the serotypes and the still-developing understanding of the virus; their unitage is therefore arbitrary Units per millilitre rather than International Units per millilitre. The secondary reagents described here inherit that convention, and all values are reported in U/mL and are traceable to the corresponding WHO Reference Reagent. Should the primary materials later be recharacterised as International Standards, the secondary reagents can be reassigned against them without repeating their manufacture or genomic characterisation.

The practical value of these materials is twofold. For routine diagnostic and surveillance laboratories, a common calibrant allows RT-qPCR results to be expressed on a traceable scale and compared between sites, which is a precondition for interpreting incidence and viral load data across a country reporting roughly a third of the global dengue burden. For diagnostic manufacturers, an indigenous reference material traceable to the WHO primary reagent allows assay performance to be reported on a WHO-traceable scale (Baylis et al., 2019) without depending on access to internationally held materials in limited supply. The genomic characterisation reported here, deposited alongside the reagents, further allows prospective users to verify in advance that their assay chemistry is matched to the material.

## Conclusion

This initiative led to the development, validation and availability for distribution of indigenous secondary reference reagents for dengue virus serotypes 1–4, each produced from an Indian isolate, characterised by whole-genome sequencing, and assigned a WHO-traceable U/mL value through a collaborative study. These reagents will support more reliable testing and provide a common reference for diagnostic and surveillance efforts, making the comparison of data between laboratories substantially more robust.

## Data Availability

All data produced in the present work are contained in the manuscript and its supplementary information. Consensus genome sequences for the four reference reagents are deposited in GenBank under accessions QB138976 (DENV-1), QB138977 (DENV-2), QB138978 (DENV-3) and QB138979 (DENV-4).

https://www.ncbi.nlm.nih.gov/nuccore/QB138976

https://www.ncbi.nlm.nih.gov/nuccore/QB138977

https://www.ncbi.nlm.nih.gov/nuccore/QB138978

https://www.ncbi.nlm.nih.gov/nuccore/QB138979

## Declarations

### Ethical approval and biosafety

Approvals and biosafety containment are stated under Ethical approval and biosafety in the Materials and Methods.

### Funding

This work was supported by the InDx (Indigenisation of Diagnostics) program and core grants of C-CAMP and NCBS.

### Competing interests

The reference reagents described here are distributed by C-CAMP/NCBS on a cost-recovery basis. No author receives any personal financial benefit from their distribution. The authors declare no other competing interests.

### Use of artificial intelligence

Generative AI (Claude Science, Anthropic) was used to assist with bioinformatic analysis of the sequencing data and editing of the manuscript text. All analyses, figures and conclusions were reviewed and verified by the authors, who take full responsibility for the content of this work.

### Author contributions

Conceptualization: T.S., C.J., L.S.S., T.B. Methodology: S.B., K.G., P.N., T.B. Investigation: S.B., K.G., P.N., J.W., B.S. Formal analysis: S.B., K.G., P.N., J.W., T.B. Validation: S.B., J.W. Resources: A.T., N.K., R.P., M.M., L.K., C.J. Data curation: K.G., P.N., B.S. Visualization: S.B., K.G., T.B. Writing – original draft: S.B., T.B. Writing – review & editing: S.B., K.G., P.N., J.W., B.S., A.T., N.K., R.P., M.M., L.K., T.S., C.J., L.S.S., T.B. Supervision: T.B. Project administration: L.S.S., T.B. Funding acquisition: T.S., L.S.S.

### Data availability

Consensus genome sequences for the four reference reagents are deposited in GenBank under accessions QB138976 (DEN1/09/25-BLSD1), QB138977 (DEN2/05/25-BLSC2), QB138978 (DEN3/03/26-BLSC3) and QB138979 (DEN4/03/26-BLSC4).

## Acknowledgements

We thank all laboratories and individuals who supported this work. We are grateful to Dr Swetha Raghavan (NCBS) for helpful input on the primer assessments and to Asmi Mehta (Navrachana University) for assistance with the stability studies. We also thank NeoDx Biotech Labs and Huwel Lifesciences for their support.

## Supplementary Information

This supplementary information accompanies the manuscript above and follows its reference list. Items are cited in the main text as Supplementary Table S1–S4, Supplementary Figure S1–S2 and Supplementary Note S1.

**Supplementary Table S1.** Sequencing and assembly metrics.

| **Reagent** | **Read pairs (M)** | **DENV reads (%)** | **Host cell background** | **Mean depth (×)** | **Positions called (%)** | **Genome (nt)** | **Ambiguous (N)** |
|---|---|---|---|---|---|---|---|
| DEN1/09/25-BLSD1 | 15.2 | 82.0 | *Aedes albopictus* (C6/36) | 302,760 | 99.89 | 10,714 | 12 |
| DEN2/05/25-BLSC2 | 15.8 | 82.2 | *Aedes albopictus* (C6/36) | 332,237 | 99.87 | 10,723 | 14 |
| DEN3/03/26-BLSC3 | 15.1 | 31.4 | *Aedes albopictus* (C6/36) | 105,058 | 99.96 | 10,707 | 4 |
| DEN4/03/26-BLSC4 | 29.0 | 74.6 | Vero E6 (*Chlorocebus sabaeus*) | 437,992 | 99.42 | 10,649 | 62 |

Genome length is of the refined consensus including terminal ambiguous positions; submitted lengths are marginally shorter after the terminal-N trimming NCBI requires (10,704, 10,711, 10,706 and 10,593 nt). The dengue read fraction is determined by how much host RNA was carried through library preparation and is not a measure of viral yield; all four libraries delivered mean genome coverage above 1 × 10<sup>5</sup>-fold. Mean depth — mean read depth across the genome. Positions called — the proportion of the consensus called at a depth of at least ten reads.

**Supplementary Figure S1.**
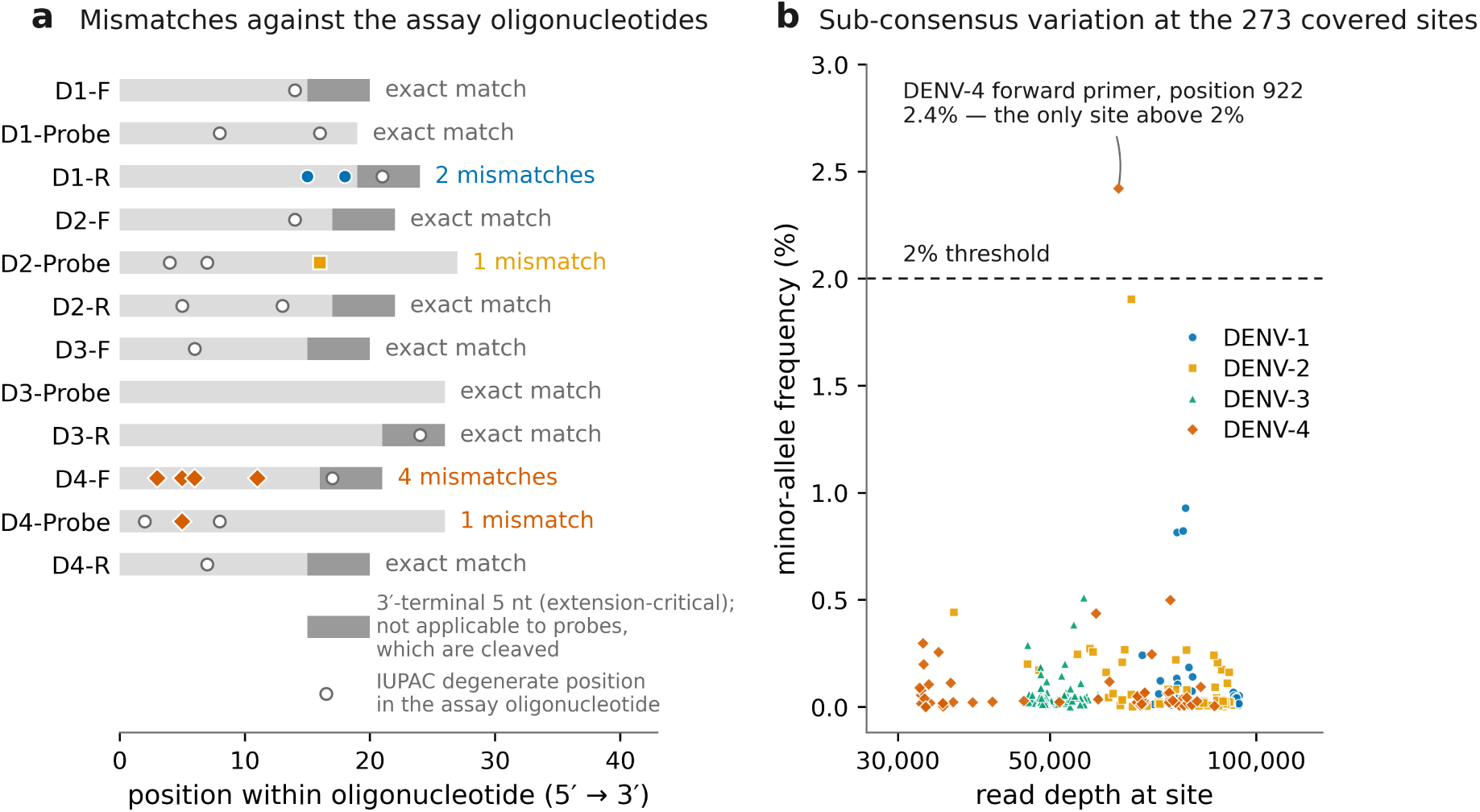
Conservation of the CDC assay primer and probe binding sites. (a) Position of each mismatch between the primer-probe sets of the CDC DENV-1–4 real-time RT-PCR assay and the corresponding reagent genome. Bars represent each oligonucleotide drawn 5′→3′ and positions are numbered along the bar in the 5′→3′ direction; the darker segment marks the 3′-terminal five nucleotides that govern extension, which does not apply to probes because they are cleaved rather than extended. Open circles mark IUPAC degenerate positions in the assay oligonucleotide; degenerate codes were expanded before comparison, so a position is scored as a mismatch only where the reagent genome falls outside the set of bases the assay specifies. (b) Minor-allele frequency against read depth for all 273 oligonucleotide-covered positions. The dashed line marks the 2% threshold below which a minor allele is not distinguishable from sequencing error at this depth; 272 of 273 positions fall below it.

**Supplementary Figure S2.**
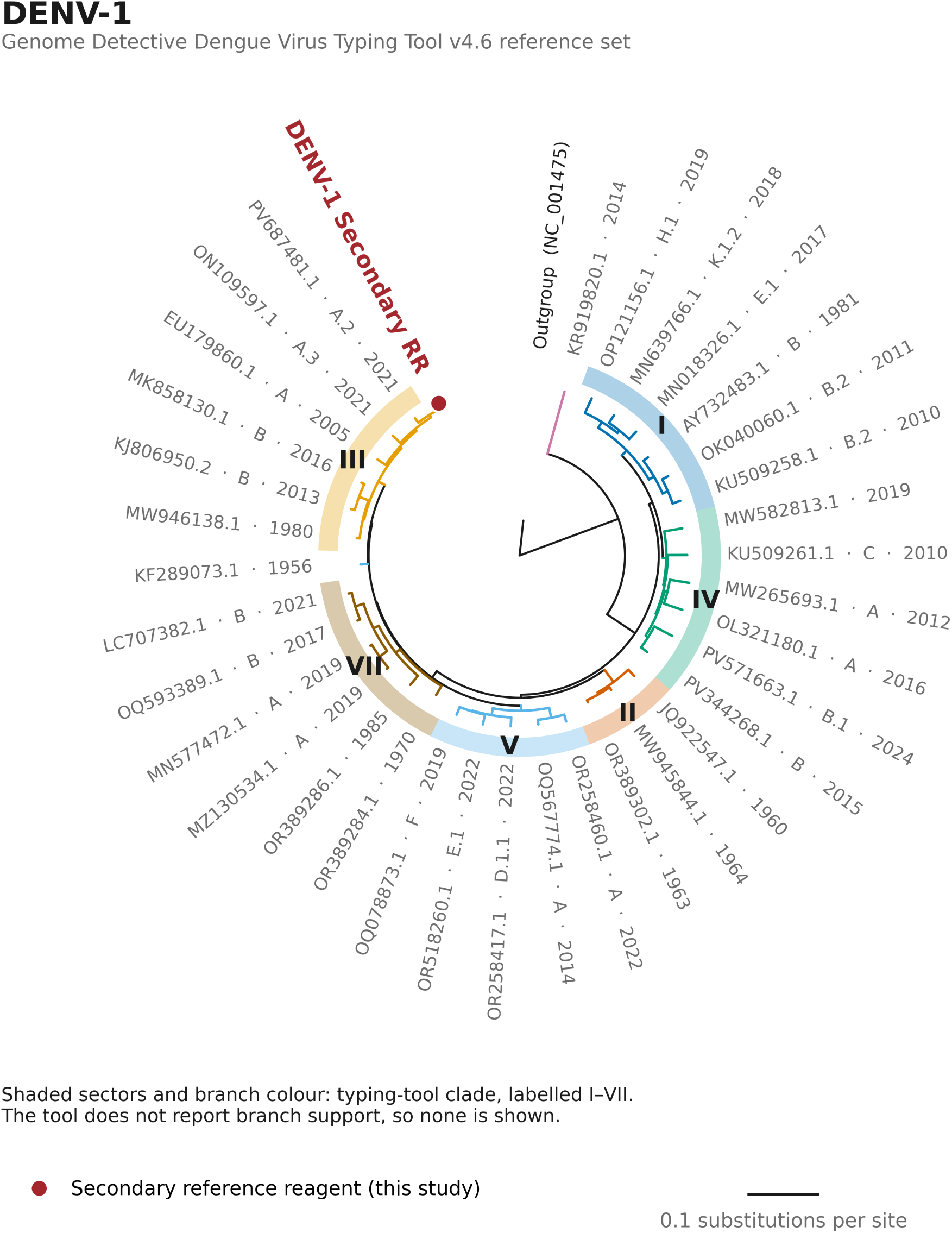
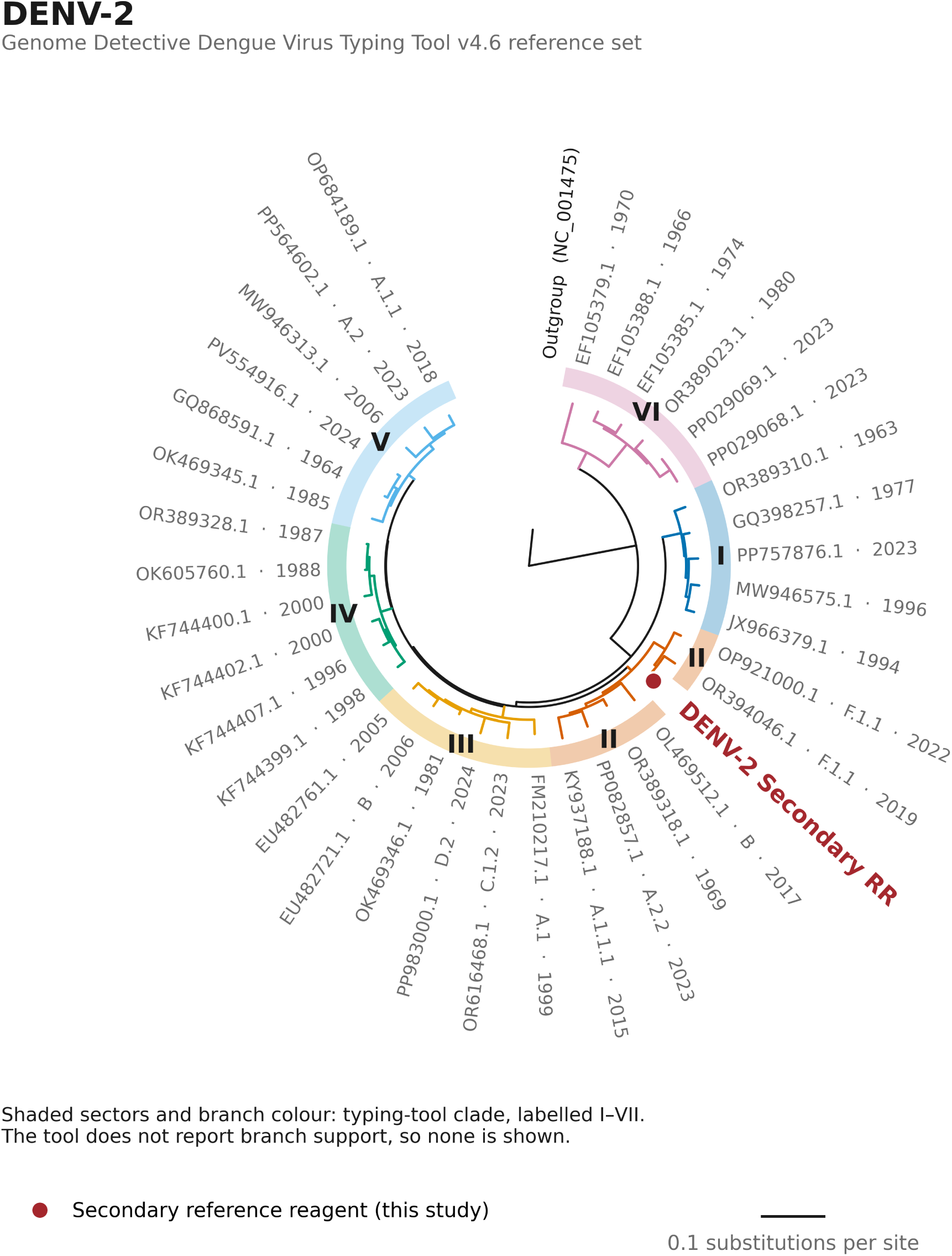
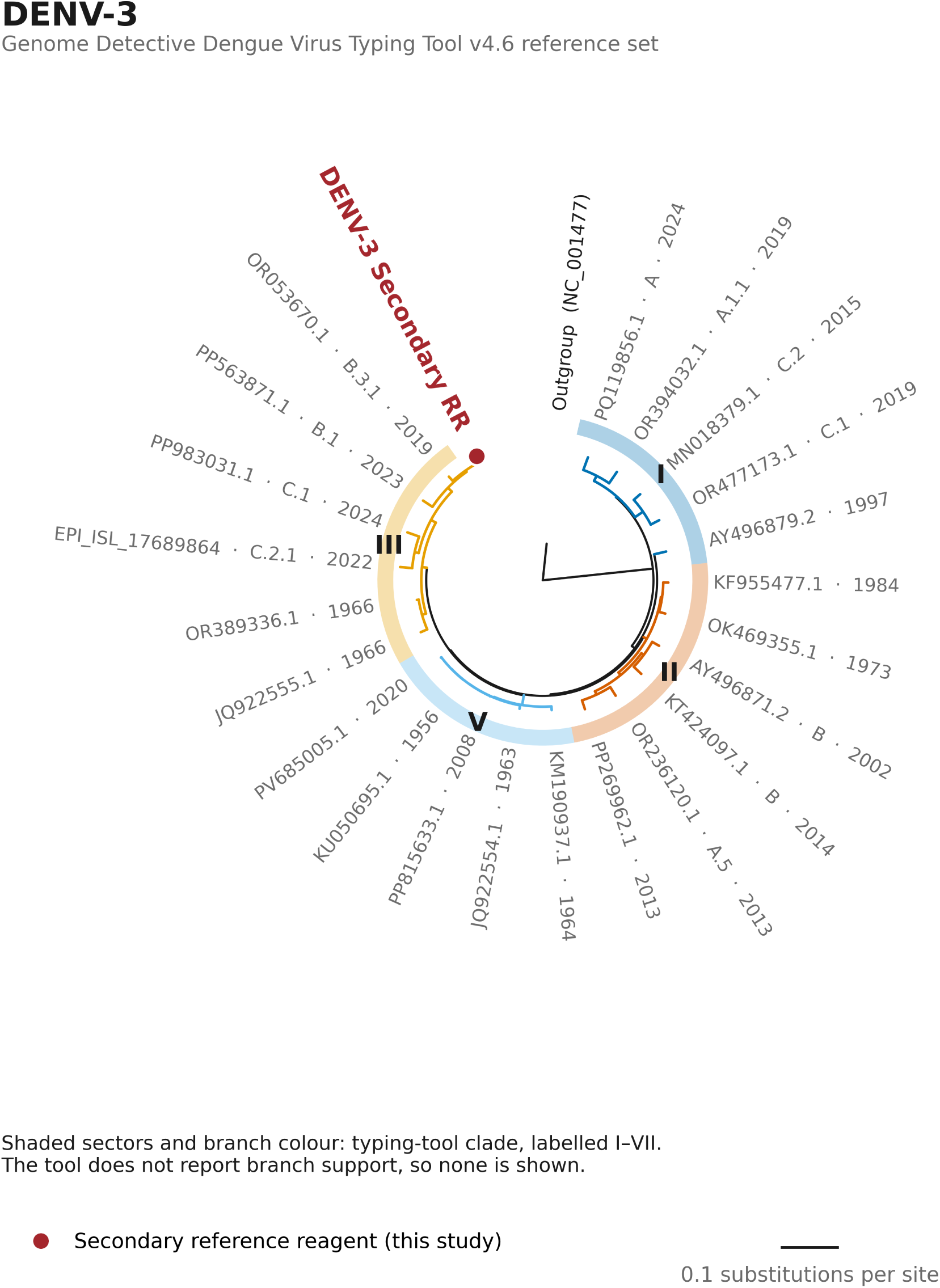
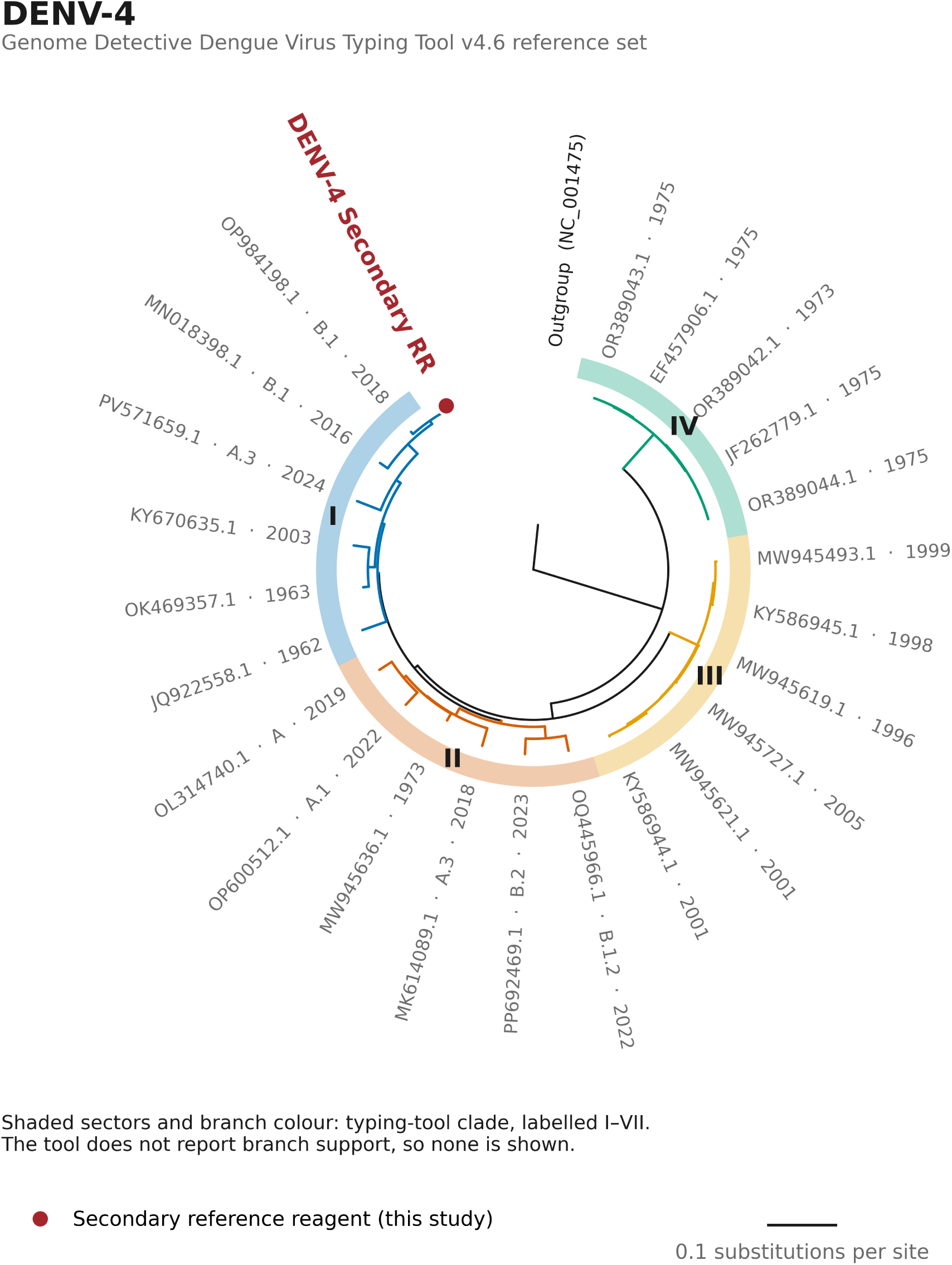
Genotype placement against the Genome Detective reference set. Circular phylogenies for (page 1) DENV-1, (page 2) DENV-2, (page 3) DENV-3 and (page 4) DENV-4, redrawn from the Newick output of the Genome Detective Dengue Virus Typing Tool v4.6 and rooted on the outgroup the tool supplies. The secondary reference reagent is marked by a filled circle and bold type. Shaded sectors and branch colour denote the typing-tool clade, labelled with the roman numeral the tool assigns; these numerals follow the tool’s own partition and are not interchangeable with classical genotype numbers. The tool does not report branch support, so none is shown. Reference tips carry GenBank accession, sublineage where assigned, and year of isolation.

**Supplementary Table S2.** Thermal stability and accelerated degradation of the DENV-1–4 Reference Reagents. Potencies are expressed as log₁₀ U/mL.

| **Reagent** | **Exposure period** | **−20 °C** | **4 °C** | **25 °C** | **37 °C** |
|---|---|---|---|---|---|
| **DENV-1** | 24 h | 5.21 | 5.22 | 5.19 | 5.11 |
|  | 1 week | 5.20 | 5.20 | 5.15 | 4.89 |
|  | 2 weeks | 5.18 | 5.20 | 5.01 | 4.49 |
|  | 4 weeks | 5.20 | 5.11 | 4.26 | 3.68 |
|  | 8 weeks | 5.22 | 5.14 | 2.57 | 2.43 |
| **DENV-2** | 24 h | 5.13 | 5.16 | 5.16 | 5.10 |
|  | 1 week | 5.11 | 5.09 | 5.12 | 5.14 |
|  | 2 weeks | 5.09 | 5.11 | 4.88 | 4.70 |
|  | 4 weeks | 5.14 | 5.06 | 4.23 | 3.58 |
|  | 8 weeks | 5.13 | 5.04 | 2.69 | 2.37 |
| **DENV-3** | 24 h | 4.48 | 4.47 | 4.49 | 4.42 |
|  | 1 week | 4.47 | 4.47 | 4.41 | 4.44 |
|  | 2 weeks | 4.46 | 4.42 | 4.27 | 4.03 |
|  | 4 weeks | 4.49 | 4.37 | 3.54 | 2.85 |
|  | 8 weeks | 4.49 | 4.31 | 2.00 | 2.27 |
| **DENV-4** | 24 h | 4.67 | 4.63 | 4.69 | 4.63 |
|  | 1 week | 4.62 | 4.65 | 4.62 | 4.35 |
|  | 2 weeks | 4.64 | 4.67 | 4.44 | 3.73 |
|  | 4 weeks | 4.65 | 4.60 | 3.77 | 2.38 |
|  | 8 weeks | 4.65 | 4.44 | 2.14 | 1.90 |

Assigned values, equal to the potency of material held at ≤ −70 °C, are 5.19 log<sub>10</sub> U/mL for DENV-1, 5.13 for DENV-2, 4.48 for DENV-3 and 4.66 for DENV-4. Potency at each interval was derived from the mean quantification cycle of three vials relative to the ≤ −70 °C baseline, converted using the mean of the six per-laboratory calibration slopes for that serotype.

**Supplementary Table S3.** Confirmation of viral inactivation by serial passage.

| **Virus (cell line)** | **Treatment** | **P1** | **P2** | **P3** |
|---|---|---|---|---|
| DENV-1 (C6/36) | Live | Detected | Detected | Detected |
| DENV-1 (C6/36) | Inactivated | Not detected | Not detected | Not detected |
| DENV-2 (C6/36) | Live | Detected | Detected | Detected |
| DENV-2 (C6/36) | Inactivated | Not detected | Not detected | Not detected |
| DENV-3 (C6/36) | Live | Detected | Detected | Detected |
| DENV-3 (C6/36) | Inactivated | Not detected | Not detected | Not detected |
| DENV-4 (Vero E6) | Live | Detected | Detected | Detected |
| DENV-4 (Vero E6) | Inactivated | Not detected | Not detected | Not detected |

Material was heat-inactivated at 60 °C for 1 h and passaged three times by transferring 10% of the spent medium onto fresh monolayers after 1 h adsorption. Not detected, Cq above 37 (undetermined) at both 24 h and 5 days after infection. Live denotes an equivalent titre of non-inactivated virus carried in parallel.

**Supplementary Table S4.**
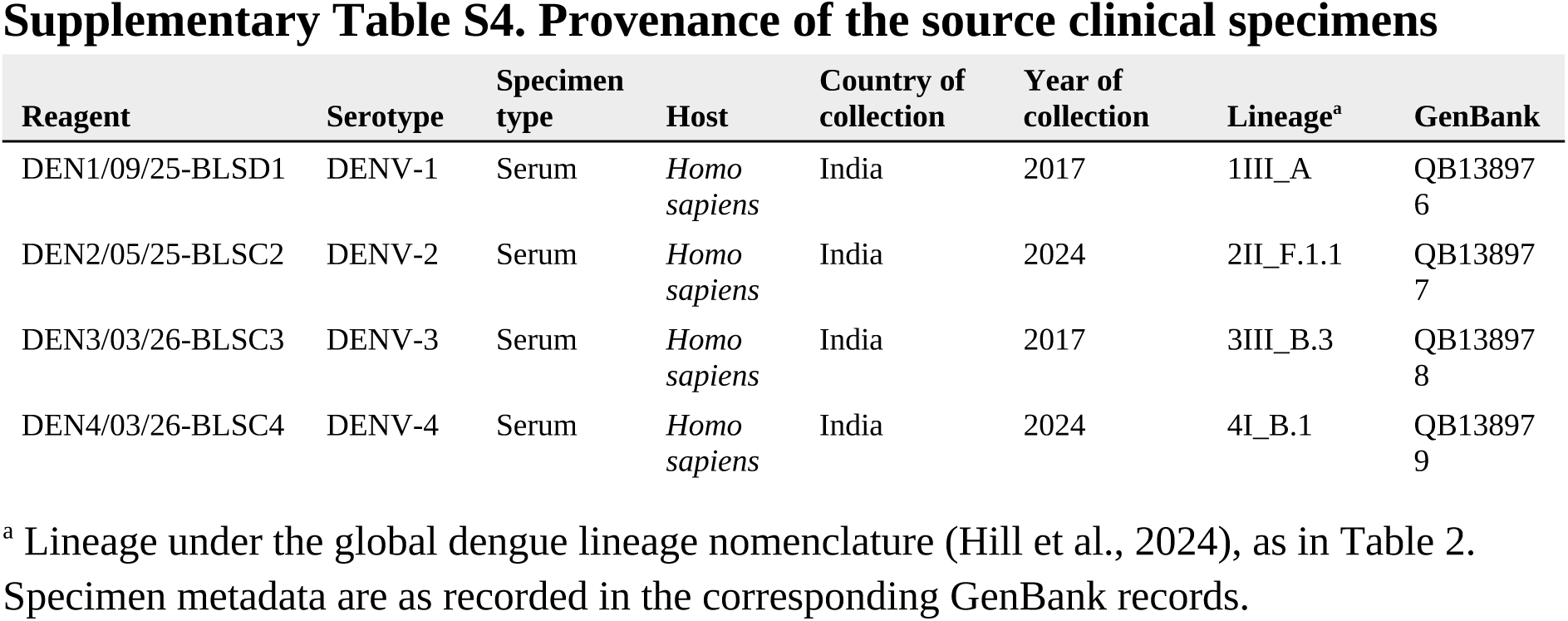
Provenance of the source clinical specimens.

| **Reagent** | **Serotype** | **Specimen type** | **Host** | **Country of collection** | **Year of collection** | **Lineage<sup>a</sup>** | **GenBank** |
|---|---|---|---|---|---|---|---|
| DEN1/09/25-BLSD1 | DENV-1 | Serum | *Homo sapiens* | India | 2017 | 1III_A | QB138976 |
| DEN2/05/25-BLSC2 | DENV-2 | Serum | *Homo sapiens* | India | 2024 | 2II_F.1.1 | QB138977 |
| DEN3/03/26-BLSC3 | DENV-3 | Serum | *Homo sapiens* | India | 2017 | 3III_B.3 | QB138978 |
| DEN4/03/26-BLSC4 | DENV-4 | Serum | *Homo sapiens* | India | 2024 | 4I_B.1 | QB138979 |

<sup>a</sup> Lineage under the global dengue lineage nomenclature (Hill et al., 2024), as in Table 2. Specimen metadata are as recorded in the corresponding GenBank records.

### Supplementary Note S1. Supporting detail on genome recovery and purity

Reads were assigned competitively against an index containing all four dengue reference genomes together with candidate host mitochondrial genomes, so that each read was placed on its best match rather than forced onto a presumed serotype. Host background was consistent with the stated culture system in every case.

Because the dengue RefSeq prototypes are seven to eight per cent divergent from contemporary circulating strains, each consensus was refined by a second mapping iteration against the sample’s own first-pass consensus. One iteration was sufficient for all four libraries, and all four refined genomes attained exactly the expected polyprotein length: 3,392 amino acids for DENV-1, 3,391 for DENV-2, 3,390 for DENV-3 and 3,387 for DENV-4.

Trace reads of non-target serotypes were present in every library at 0.027–0.236% of dengue-assigned reads. Strain-level reconstruction showed that these carried the private substitutions of a co-sequenced library rather than those of an independent lineage. The quantification-cycle difference measured by serotype-specific RT-PCR on the same lots bounds foreign content in the filled vials at no more than 0.0045% of genome copies, six- to fifty-two-fold below the apparent sequencing figure. The direction of that discrepancy is informative: index hopping in a multiplexed run inflates apparent cross-library content but cannot influence a quantitative PCR performed on the vial, so the vial measurement is the one that characterises the reagent. Laboratories assaying these materials at high input may observe specific but negligible amplification of a non-target serotype approximately fifteen or more cycles above the intended target.

Of the twelve CDC assay oligonucleotides, eight matched the reagent genome exactly. The DENV-1 reverse primer carried two mismatches, the DENV-2 probe one, the DENV-4 forward primer four and the DENV-4 probe one. The DENV-4 forward-primer mismatches are a genuine feature of this isolate rather than a sequence error: the same primer matches the DENV-4 RefSeq prototype without mismatch, so the differences reflect divergence between a contemporary Indian isolate and a prototype strain of the 1980s. Across the 273 oligonucleotide-covered positions, the single minor allele above 2% reached 2.4%, at which frequency 97.6% of templates carry the consensus base.

## Notes

### Author Declarations

The Institutional Human Ethics Committee of the National Centre for Biological Sciences, Tata Institute of Fundamental Research, Bengaluru, India gave ethical approval for this work (reference NCBS-35-IHEC/12.11.2024/LS-2(N)/4).

